# 1H-MRS GABA in chronic insomnia and following cognitive behavioural therapy

**DOI:** 10.64898/2026.12.23.26371262

**Authors:** Clara Vo-Dignard, Niels T. de Joode, Aurore A. Perrault, Mathilde Reyt, Florence Borgetto, Kirsten Gong, Emma-Maria Phillips, Nyissa A. Walsh, James Garneau, Lukia Tarelli, Jennifer McGrath, Josée Savard, Sophie Schwartz, Jean-Philippe Gouin, Thien Thanh Dang-Vu

**Affiliations:** Department of Neuroscience, Université de Montréal, Montreal, Canada; Centre de Recherche de l’Institut Universitaire de Gériatrie de Montréal, Santé Québec Centre-Sud-de-l’Ile de Montréal, Montreal, Canada; Sleep, Cognition and Neuroimaging laboratory, Department of Health, Kinesiology and Applied Physiology and Center for Studies in Behavioral Neurobiology, Concordia University, Montreal, Canada; Department of Anatomy and Neuroscience, Amsterdam UMC, Vrije Universiteit Amsterdam, Amsterdam, the Netherlands; Sleep and Circadian Research Group, Woolcock Institute of Medical Research, Macquarie University, Sydney, Australia; School of Health, Concordia University, Montreal, Canada; Department of Psychology, Concordia University, Montreal, Canada; Signals Laboratory, Department of Psychology, Binghamton University (SUNY), Binghamton, USA; School of Psychology, Centre de recherche du CHU de Québec-Université Laval and Cancer Research Center, Université Laval, Québec City, Canada; Department of Neuroscience, University of Geneva, Geneva, Switzerland

**Keywords:** Cognitive Behavioural Therapy, Gamma-Aminobutyric Acid, Insomnia, Magnetic Resonance Spectroscopy, Sleep Disorders

## Abstract

Impaired inhibitory brain processes, via altered GABAergic neurotransmission, have been hypothesized to contribute to hyperarousal in chronic insomnia (CI), although findings are mixed. Cognitive behavioural therapy for insomnia (CBTi) is the first-line treatment for chronic insomnia, yet its effects on hyperarousal processes remain largely understudied. This secondary analysis of a randomised controlled trial investigates differences in GABA concentrations in the anterior cingulate cortex (ACC) between CI participants (n=57) and good sleepers (GS; n=20) and changes following CBTi. Associations between GABA and sleep or insomnia symptoms were also explored. Tissue-corrected GABA+ (GABA+macromolecules) and GABA+/Glx (glutamate+glutamine) ratio were obtained using magnetic resonance spectroscopy at 3T at baseline and following CBTi (n=26) or waitlist (n=25). Baseline comparisons correcting for age and sex showed no significant insomnia-related differences in ACC GABA+ or GABA+/Glx (p_s_>0.05). Linear mixed models showed no change in metabolites following CBTi or waitlist (p_s_>0.05). However, baseline GABA+/Glx was associated with subjective sleep latency, and lower GABA correlated with more subjective and objective nocturnal arousals (p_s_<0.05). While ACC GABA+ and GABA+/Glx appear preserved in individuals with CI compared to GS, and unchanged following CBTi, our findings suggest GABA and excitatory-inhibitory balance in the ACC may contribute to sleep complaints in insomnia. (https://clinicaltrials.gov/study/NCT04024787)

## Introduction

Chronic insomnia (CI) is a major cause of sleep difficulties among the adult population, with an estimated global prevalence of 16.2% (Benjafield et al. 2025). The disorder is defined by the Diagnostic and Statistical Manual of Mental Disorders (DSM-5) as difficulties initiating sleep, maintaining sleep, and/or early morning awakenings, occurring minimally 3 days per week over 3 months, coupled with clinically significant distress or impacting daily functioning (American Psychiatric Association 2022). CI has been associated with lower quality of life (Lucena et al. 2020) and negative health outcomes such as anxiety, depression (Taylor et al. 2005), cardiovascular events (Q He et al. 2017), and neurological disorders (Almondes et al. 2016; de Bergeyck and Geoffroy 2023), thereby representing a major health and societal issue. However, the effects of CI on brain processes as well as the mechanisms contributing to the disorder and its symptomology remain poorly understood (Dressle et al. 2025).

Hyperarousal is a central concept to our understanding of the pathophysiology of insomnia (Kalmbach et al. 2018). It can comprise both a heightened arousal throughout the day and a failure to de-arouse come nighttime (Dressle and Riemann 2023). At the cortical level in particular, the expected decrease in cerebral metabolism measured by positron emission tomography at sleep onset appears to be lessened in the anterior cingulate cortex (ACC) of individuals with insomnia (Nofzinger et al. 2004), with increased arousal persisting during sleep and leading to more time awake during the night (Nofzinger et al. 2006). Moreover, studies using electroencephalography (EEG) have shown impaired inhibition of wake-related processes at sleep onset amongst people with insomnia (Bastien et al. 2008; Cortoos et al. 2014; Yu et al. 2024), and increased high frequency spectral power during sleep (Zhao et al. 2021; Dressle et al. 2023) Therefore, dysfunction in inhibitory processes has been hypothesized as a key mechanism responsible for cortical hyperarousal in insomnia (Kay and Buysse 2017; Dressle and Riemann 2023).

In this regard, studies have suggested alterations in GABAergic inhibition in insomnia. GABA (or γ-aminobutyric acid) being the primary inhibitory neurotransmitter in the brain, GABAergic interneurons are tightly involved in the neuronal circuitry responsible for the regulation of sleep-wake cycles (Oishi et al. 2023), and in initiating and maintaining sleep (Sherin et al. 1996). Hence, GABA-A receptors are a major target for pharmacological treatment of insomnia, specifically benzodiazepine receptor agonists such as benzodiazepines and Z-drugs (Gottesmann 2002; Lie et al. 2015). In addition, genetic polymorphisms and mutations in the GABAergic system have been associated with insomnia (Buhr et al. 2002; Watanabe et al. 2022). GABA receptors and their RNA levels also appear to be reduced in mouse models of insomnia (Varinthra et al. 2024) and in the serum of humans with insomnia respectively (Xiang et al. 2023).

Proton magnetic resonance spectroscopy (1H-MRS) is a non-invasive neuroimaging technique allowing in vivo measurement of various neurometabolites, including neurotransmitters GABA, likely reflecting mostly extra-synaptic GABA involved in tonic inhibition (Stagg 2014), and glutamate (Glu) (Mullins et al. 2014). 1H-MRS has been used to investigate neurotransmission in persons with insomnia. Studies have found lower GABA levels globally (Winkelman et al. 2008), and more specifically in the occipital cortex, ACC (Plante et al. 2012) and thalamus (Dai et al. 2026) compared to GS, although those results have not been replicated by others (Spiegelhalder et al. 2016; Benson et al. 2020). S Park et al. (2020) have also reported reduced GABA in the ACC/medial prefrontal cortex of individuals with short sleep duration (<6h). On the contrary, a study by Morgan et al. (2012) has observed higher GABA in the occipital cortex in individuals with insomnia. Although these observations suggest involvement of the GABAergic system in the mechanisms of CI, whether and in what manner these concentrations are altered in CI, and which aspects of sleep they relate to remain unclear.

Moreover, brain function is a result of both excitatory and inhibitory neurotransmissions co-existing in a dynamic balance (Vogels and Abbott 2009; Sohal and Rubenstein 2019). Excitatory-inhibitory (E/I) balance can be estimated with MRS using the ratio between GABA and Glu (Rideaux et al. 2022), though it has not been previously reported as such in CI.

Studies using MRS and other modalities have identified the ACC as particularly involved in the pathophysiology of CI (Nofzinger et al. 2006; Plante et al. 2012; Reimann et al. 2023). This important integrative region stands at the functional intersection for cognition, emotion and physiological arousal (Critchley et al. 2003; Stevens Francis et al. 2011). In particular, GABA in the ACC acts as a regulator of function and connectivity in the major brain networks (Levar et al. 2019). In light of this, it was chosen as region of interest for this study.

The first line recommended treatment for CI is cognitive-behavioural therapy for insomnia (CBTi) (Riemann et al. 2017; Morin et al. 2024).This multimodal psychological intervention targets dysfunctional cognitions and maladaptive behaviours surrounding sleep and has been proven effective in reducing insomnia symptoms with long-term benefits (Edinger et al. 2021; Furukawa et al. 2024a; 2024b), without the adverse effects and risks associated with the use of sedative-hypnotic drugs targeting GABA-A receptors (Brandt and Leong 2017; Morin et al. 2024). CBTi has been shown to reduce self-reported hyperarousal as measured by the Pre-Sleep Arousal Scale (PSAS) (Vincent and Lewycky 2009; Kalmbach et al. 2019). Certain studies also suggest an effect of CBTi on some neuronal markers of CI, such as normalisation of task-based functional magnetic resonance imaging (MRI) activation (Altena et al. 2008; SJ Kim et al. 2017), changes in cortical and sub-cortical functional connectivity (Lee et al. 2018; HY Park et al. 2020), increased cortical thickness (McCrae et al. 2018), and changes in EEG-measured spectral power during non-rapid eye movement sleep (Krystal and Edinger 2010; Sforza et al. 2026), although others have reported no changes (Stoffers et al. 2014; Gong et al. 2026). However, many neuroimaging findings in insomnia have not been studied following CBTi, particularly markers of hyperarousal such as GABAergic inhibition. Much remains to be understood regarding the effects of CBTi on the brain and the neurobiological pathways underlying treatment outcomes (Altena et al. 2023).

Therefore, this study firstly aimed to determine if GABA levels in the ACC differ between persons with CI and healthy good sleepers (GS). We hypothesised that GABA levels would be lower in CI compared to GS. Secondly, we aimed to determine if CBTi would induce changes in ACC GABA levels of CI participants post-treatment, compared to a waitlist condition. If GABAergic inhibition is initially altered, we hypothesized that CBTi could partially restore GABA levels.

In addition, exploratory analyses evaluated how metabolite levels relate to subjective and objective sleep parameters and insomnia-related symptoms. GABA/Glx(=Glu+glutamine(Gln)) ratio was also investigated as an estimate of excitatory-inhibitory balance. Moreover, insomnia with short sleep duration has been proposed as a more severe phenotype of the disorder and can differ in physiological measures and treatment response (Vgontzas et al. 2013; D He et al. 2023); its effects on our primary outcomes were therefore explored. To extend our understanding of neurometabolites changes in CI, N-acetylaspartate (tNAA), marking neuronal integrity, choline (tCho), reflecting changes in cellular membrane, and myo-insolitol (m-Ins), linked to inflammation and glial activation, were investigated as additional markers of brain health (Maddock and Buonocore 2012). Finally, to further investigate potential effects of age, insomnia duration and sex on our results, we briefly explored their effects on metabolite levels.

## Materials and Methods

### Participants

This study is a secondary analysis derived from a randomised controlled trial investigating neuroimaging biomarkers of CBTi response (NCT04024787) as described in Gong et al. (2026). Participants were recruited from community and clinical settings in the Montreal (Quebec, Canada) area. All participants had to be between 25 and 65 years of age. CI participants were eligible if fulfilling criteria for insomnia disorder according to the International Classification of Sleep Disorders, 3^rd^ edition (American Academy of Sleep Medicine 2014). Control participants were individuals self-defining as good sleepers and reporting no sleep complaints. Individuals were excluded if presenting a medical condition likely to affect sleep, severe cognitive impairment, a diagnosed mental disorder, or a sleep disorder other than CI, including sleep apnea (Apnea-hypopnea index>5) and periodic limb movement (>15/h) as assessed through an eligibility polysomnography (PSG). Additional exclusion criteria included night or rotational shiftwork, excessive consumption of alcohol (> 10/week), cigarettes (>10/day), cannabis (>1/week) or illicit drugs (>1/month), pregnancy or MRI counterindications. Finally, participants were asked to refrain from using psychoactive medication, including sedative-hypnotic medication, starting 2 weeks prior to the start of the study.

### Study design

Eligibility was assessed through a telephone screening, semi-structured diagnostic interview, and eligibility and habituation PSG at Concordia University School of Health. All eligible participants underwent 2 weeks of baseline assessments (V1) which included an MRI session, a PSG, clinical evaluations, and consensus daily sleep diary (Carney et al. 2012). CI participants were then randomised into a group receiving immediate CBTi (TX) or a waitlist control group (WL). The CBTi program consisted of 8 individual sessions spanning 12 weeks (4 weekly + 4 bi-weekly) with a clinical psychologist or supervised clinical psychology doctoral student addressing: psychoeducation, sleep hygiene, stimulus control, sleep restriction, relaxation strategies, and cognitive therapy (Morin and Espie 2003). The assessments done at baseline were repeated for CI participants following intervention or waitlist (V2) (Fig 1).

**Fig 1.**
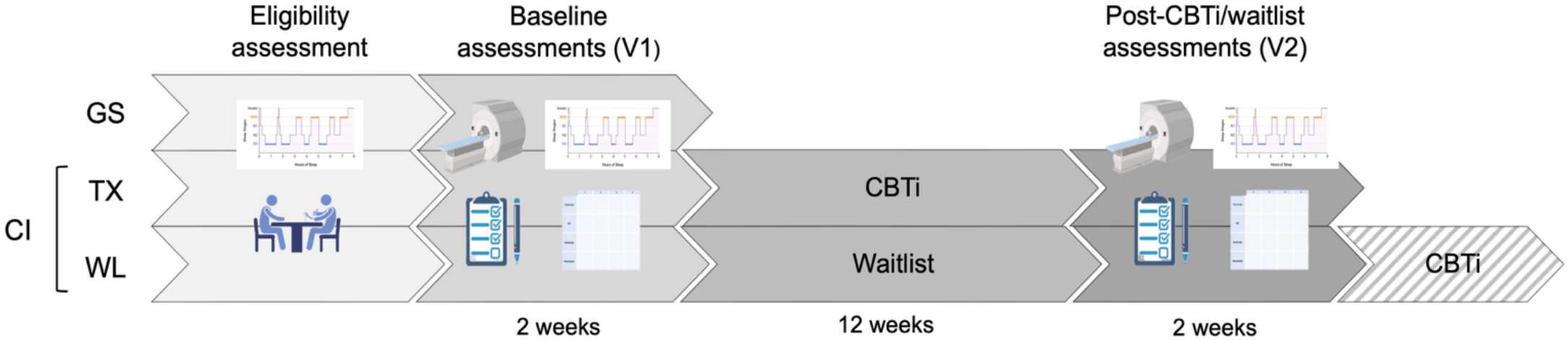
Study timeline. The main steps of the study for each group are shown. Following eligibility assessments, which included semi-structured interviews and a PSG, good sleeper (GS) and chronic insomnia (CI) participants underwent 2 weeks of baseline assessments (V1), which included MRI, PSG, questionnaires and sleep diaries. Insomnia participant then underwent 12 weeks of either CBTi (TX) or waitlist (WL), followed by 2 weeks of post-CBTi/waitlist assessments (V2).

Clinical evaluations included self-report questionnaires, notably the Insomnia Severity Index (ISI) quantifying insomnia severity through 7 items rated on a 5-point Likert scale, the Pittsburgh Sleep Quality Index (PSQI) assessing sleep quality through 7 components rated from 0 to 3, higher scores signifying lower sleep quality (Buysse et al. 1989), the Ford insomnia response to stress test (FIRST) assessing vulnerability to sleep disturbances in stressful situations (sleep reactivity) through 9 items rated from 1 to 4 (Drake et al. 2004), and the Pre-Sleep Arousal Scale (PSAS) assessing clinical somatic and cognitive arousal before sleep onset through 16 items rated from 1 to 5 (Nicassio et al. 1985). The ISI was used to quantify CBTi outcome (Bastien et al. 2001), a reduction of 6 points on the ISI being considered a clinically significant response (Qin et al. 2024), and a post-treatment ISI score ≤7 signifying remission (Furukawa et al. 2024a).

Subjective sleep parameters were averaged from 14 days of consensus sleep diary at pre- and post-intervention timepoints, including participants with a minimum of 7 days (Borba et al. 2020). Total sleep time (TST), sleep onset latency (SOL), number of awakenings, time awake after sleep onset (WASO) and sleep efficiency (SE) (=TST/time in bed) were extracted from sleep diaries. Objective sleep was evaluated through PSG using SOMNOmedics amplifiers (Somnomedics GmbH, Germany) with 512 Hz sampling frequency. Scoring was done using the Wonambi python toolbox (https://github.com/wonambi-python/wonambi) by two expert scorers according to AASM recommendations (American Academy of Sleep Medicine 2023). TST, SOL, WASO, and Arousal Index (=awakenings/TST) were derived from PSG.

This study received ethical approval by the Central research ethics committee of the Quebec Ministry of Health and Social Services (CCER 19-20-04). All participants gave informed consent preceding participation. More information on study protocol can be found in Gong et al. (2026).

### Magnetic resonance imaging and 1H-Magnetic resonance spectroscopy

MRI acquisitions were performed using a 3T GE Discovery M750 scanner with a 32-channel Nova headcoil. The Mescher–Garwood Point Resolved Spectroscopy (MEGA-PRESS) sequence (echo time (TE)=68 ms, repetition time (TR)=2000 ms, 352 transients, 44 total averages with 22 averages per subspectrum, F1=5000 Hz, 4096 points) was used to acquire GABA-edited MRS in the evening (7:30-8:30 p.m) before PSG, with editing pulses applied at 1.9 ppm (ON) and 7.5 ppm (OFF) (Peek et al. 2023). Scanner water suppression and shimming methods were used (General Electric Company 2009). Metabolites were measured within a 30 × 20 × 25 mm^3^ voxel in the dorsal ACC (Fig 2.A).

**Fig 2.**
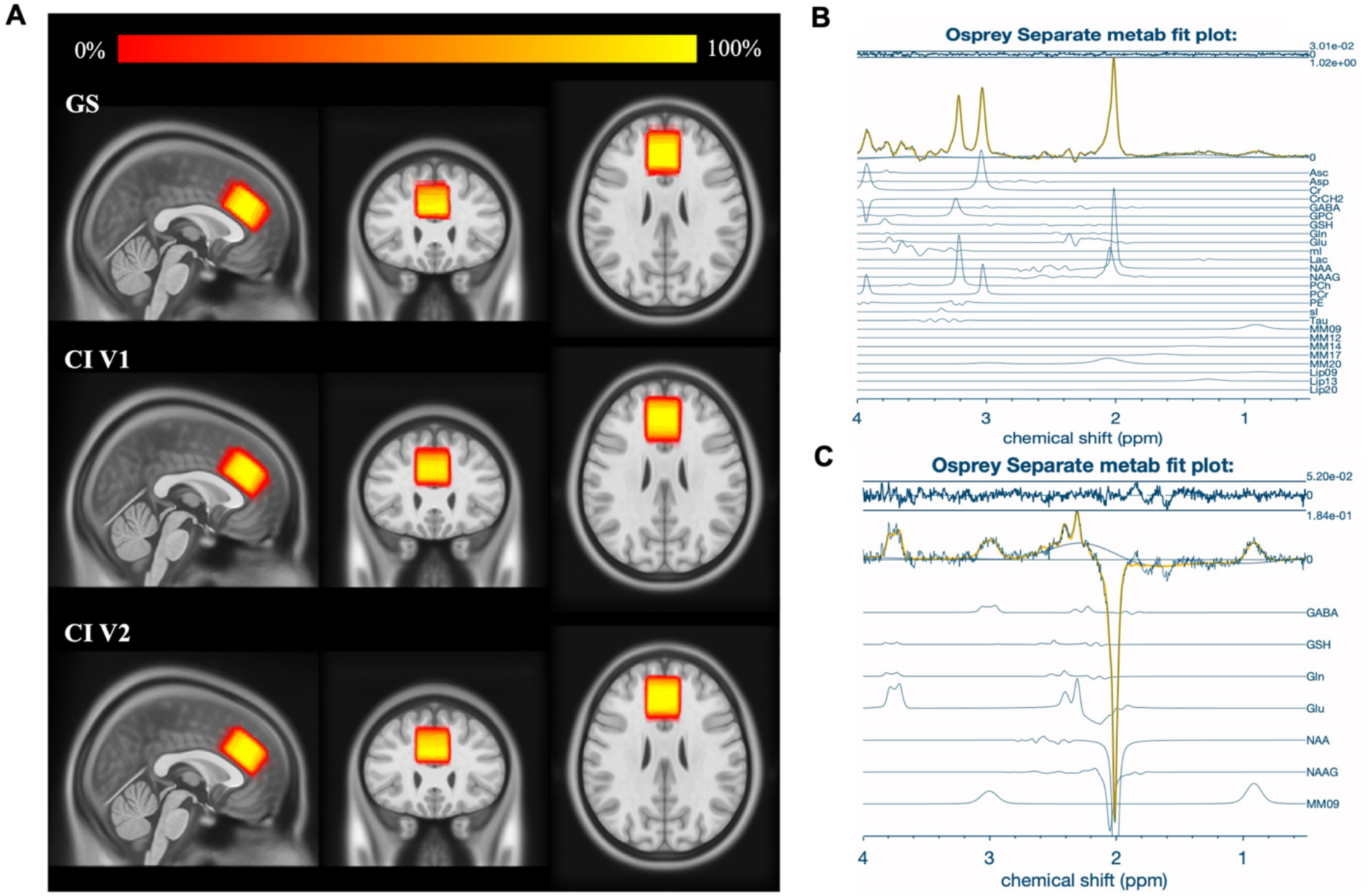
(A) Averaged voxel placements in the ACC from good sleepers (GS) and insomnia participants (CI) overlayed on a standard MNI152 brain (Fonov et al. 2009). Yellow indicated higher overlap between participants (B-C) Representative edit-OFF (B) and difference (C) spectra. The fitted spectra (in yellow) are overlaid on the raw pre-processed spectra (in blue). V1: baseline assessment, V2: post-treatment/waitlist assessment, ppm: parts per million, ACC: anterior cingulate cortex, MNI: Montreal Neurological Institute.

MRS data were co-registered and segmented using anatomical T1-weighted acquisitions. The T1-weighted acquisition acquired closest in time to MRS was used (MP-RAGE sequence (n=10): TE=3.06 ms, TR=7908 ms, flip angle=12°, FOV=450 mm, matrix=256 × 256 mm, voxel size=1 mm^3^, or (n=118) TE=1.9 ms, TR=5800 ms, flip angle=12°, FOV=256 mm, matrix=128 × 128 mm, voxel size=2 mm^3^).

### Data processing and quality control

Data processing was done using Osprey (version 2.10) (Oeltzschner et al. 2020). Pre-processing included eddy-current correction, probabilistic frequency and phase alignment, averaging of individual spectra and water suppression. Edit-OFF and difference spectra were modeled between 0.5 ppm and 4 ppm with a knot spacing of 0.55 ppm. Fitting included the 19 default metabolites, 5 macromolecules and 3 lipids. Examples of fitted spectra are shown in Fig 2.B and C.

Water-scaled concentrations corrected for tissue fractions of gray matter, white matter and cerebrospinal fluid (CSF) (i.u) (Gussew et al. 2012; Oeltzschner et al. 2020) of GABA+ (=GABA + contaminating macromolecules) were used as primary outcome. Ratios to creatine (tCr) concentrations were reported in supplementary materials to allow comparison with previous literature. GABA+ was extracted from the difference spectra, whereas other metabolites were extracted from the Edit-OFF spectra.

Fixed quality criteria were defined to ensure validity and reproducibility of our results (Lin et al. 2021; Near et al. 2021). Spectra were excluded if presenting one or more of the following: incorrect voxel size, signal to noise ratio (SNR) < 12, full width at half maximum (FWHM) for water > 13 Hz (Juchem et al. 2021) or Cramér-Rao lower bound ratio (CRLB) of GABA+ > 20%. Additionally, spectra were excluded for analyses of other metabolites if they had a CRLB > 15% for Glx or > 20% for tNAA, tCho and m-Ins. Visual quality control was done to check for additional important artefacts (Kreis 2004). An overview of MRS protocol is presented in Table S1.

### Statistical analyses

Hypotheses and planned analyses for this study were pre-registered prior to data analysis on Open Science Framework (https://osf.io/73kev).

### Insomnia-related differences

To assess whether GABA+ concentrations differ in CI compared to GS, the two groups were compared using a robust analysis of covariance (ANCOVA), controlling for age and sex.

### Treatment effects

To assess effect of CBTi on metabolites, a linear mixed effects model was used, with metabolite levels as outcome variable, Time (V1 or V2), Group (TX or WL) and their interaction (Group × Time) as fixed effects, accounting for age and sex as covariates and including a random intercept to account for repeated measures within individuals. All datapoints with adequate MRS quality were included in the model in an intention-to-treat approach, without imputation of missing data. Simulation-based testing (*DHARMa* (Hartig 2024)) was used to assess normality and homogeneity of variance and exclude outliers. Effect sizes of significant changes were reported as Cohen’s d (d’) calculated from estimated marginal means with the model’s residual standard deviation as standardizer (0.2=small effect size, 0.5=medium and 0.8=large).

### Secondary outcomes

Insomnia-related comparisons and treatment effect analyses were repeated using GABA+/tCr and GABA+/Glx.

Linear regression was used to evaluate how metabolite levels relate to sleep and hyperarousal questionnaires (ISI, PSQI, FIRST, PSAS) and to subjective and objective sleep parameters, while accounting for insomnia diagnosis. Metabolite concentrations, Group (CI or GS) and their interaction (Concentration × Group) were used as regressors and the score/sleep parameter as dependent variable. To further explore how sleep parameters and metabolites correlate independently in CI and GS, Pearson’s correlations or a non-parametric equivalent with partial correlation for age were used in each group. Benjamini-Hochberg FDR correction was applied across PSG or sleep diary-measured sleep parameters within groups. To then assess these associations with the effect of CBTi, linear mixed effects models were used with the sleep parameter as the dependent variable, Time, Intervention group (TX or WL), Concentration change (Δ=V2-V1), their interaction (Time × Group × Δ[metabolite]) and Mean concentration (|V1+V2|/2) as fixed-effects. All models included age and sex as covariates. Significant interactions were investigated using Tukey HSD tests and simple slope analysis.

To assess effect of objective sleep duration (<6h or ≥6h), as determined by V1 PSG, a Kruskal–Wallis test was used to compare V1 GABA between groups, and the sleep duration group was subsequently added as a variable in the treatment effect model.

A bilateral p value <0.05 was used to assess significance. All analyses were done using R 4.4.1 (Posit team 2024). R packages *effectsize* (Mattan S. Ben-Shachar et al. 2020)*,car* (Fox and Weisberg 2019), *robust* (Wang et al. 2024), *ppcor* (S Kim 2015), *lme4* (Bates et al. 2015), *emmeans* (Lenth and Piaskowski 2025) and *interactions* (Long 2024) were used for statistical analyses.

## Results

### Sample characteristics

In this study, 57 individuals with CI and 20 GS completed MRS acquisition at V1. CI participants were predominantly female (67%) with a mean age of 44.0±11.1 years (Table 1). The GS were aged 36.8±11.5 years and were significantly younger than CI participants (W=351, p=0.011). Groups did not differ in sex distribution (χ²=1.11, p=0.291). The CI group presented higher scores compared to the GS group on the ISI (W=2, p<0.001) and PSQI (W=16.5 p<0.001), indicating more insomnia severity and worse sleep quality, and FIRST (t=-4.86, p<0.001) and PSAS (W=196, p<0.001), indicating higher sleep reactivity and pre-sleep arousal.

**Table 1.**
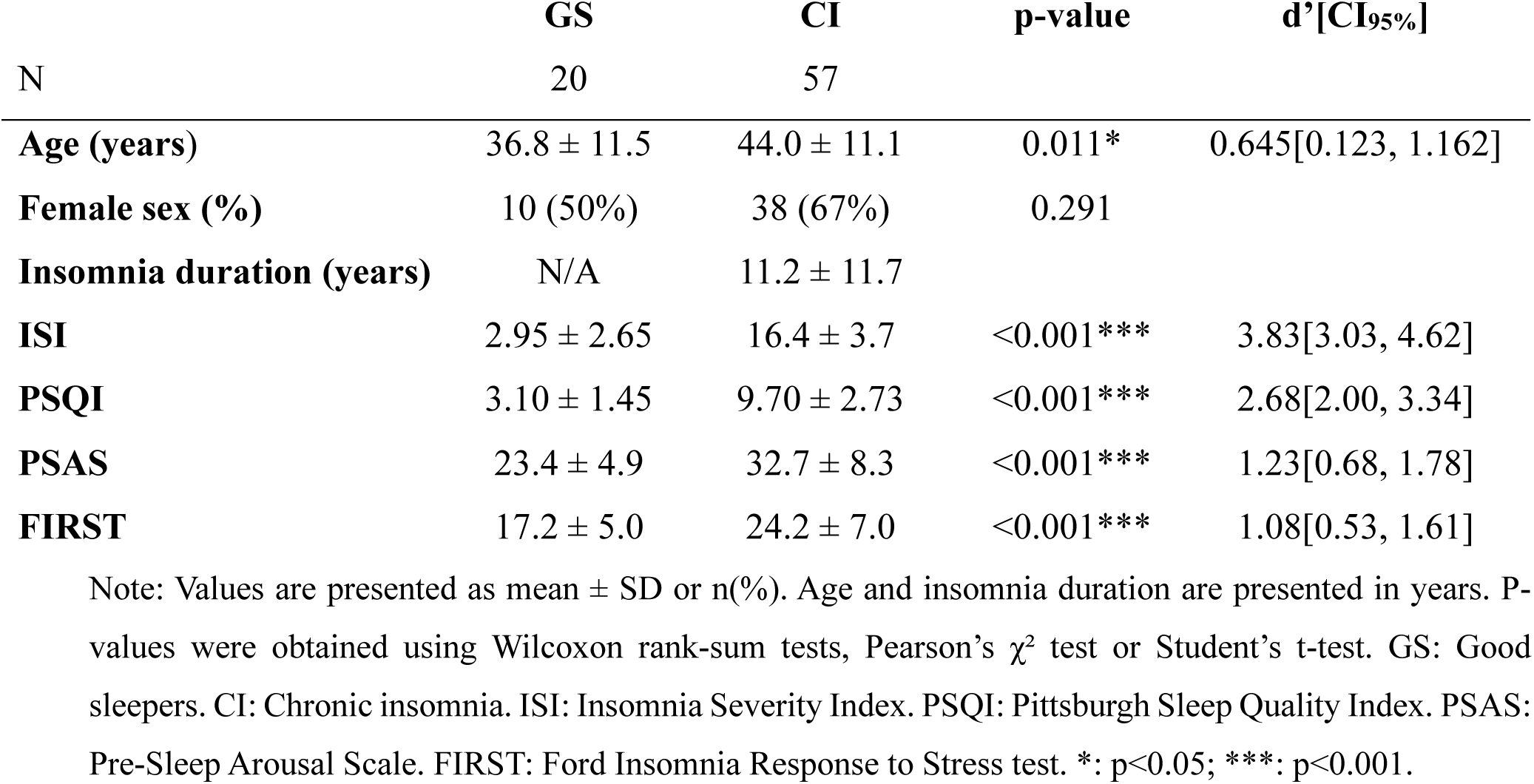
Sample characteristics at V1.

Fifty-one participants (91%; 26 TX, 25 WL) of the 56 randomised (29 TX, 27 WL) completed V2 assessments. TX and WL groups did not differ in demographic characteristics (Table S2). CBTi was shown to be efficacious, significantly reducing insomnia severity (−9.58±5.59 points in ISI score; t=10.9, p<0.001) and improving sleep quality (−4.80±3.24 points in PSQI score; t=6.98, p<0.001). Within the TX group, 22 of the 26 participants (85%) responded to CBTi and 19 (73%) achieved remission according to ISI scores, while in the WL group, 5 (20%) had a clinically significant improvement in ISI and 3 (12%) achieved remission.

### 1H-MRS Quality control

After quality control, 45 CI (21 TX, 24 WL) and 18 GS were included in the main analyses at V1, and 22 TX and 23 WL at V2. Reasons for exclusion are presented in Figure 3. No significant difference in quality measures was observed across groups or timepoints (Table S3). Quality measures and voxel composition are presented in supplementary Table S3.

**Fig 3.**
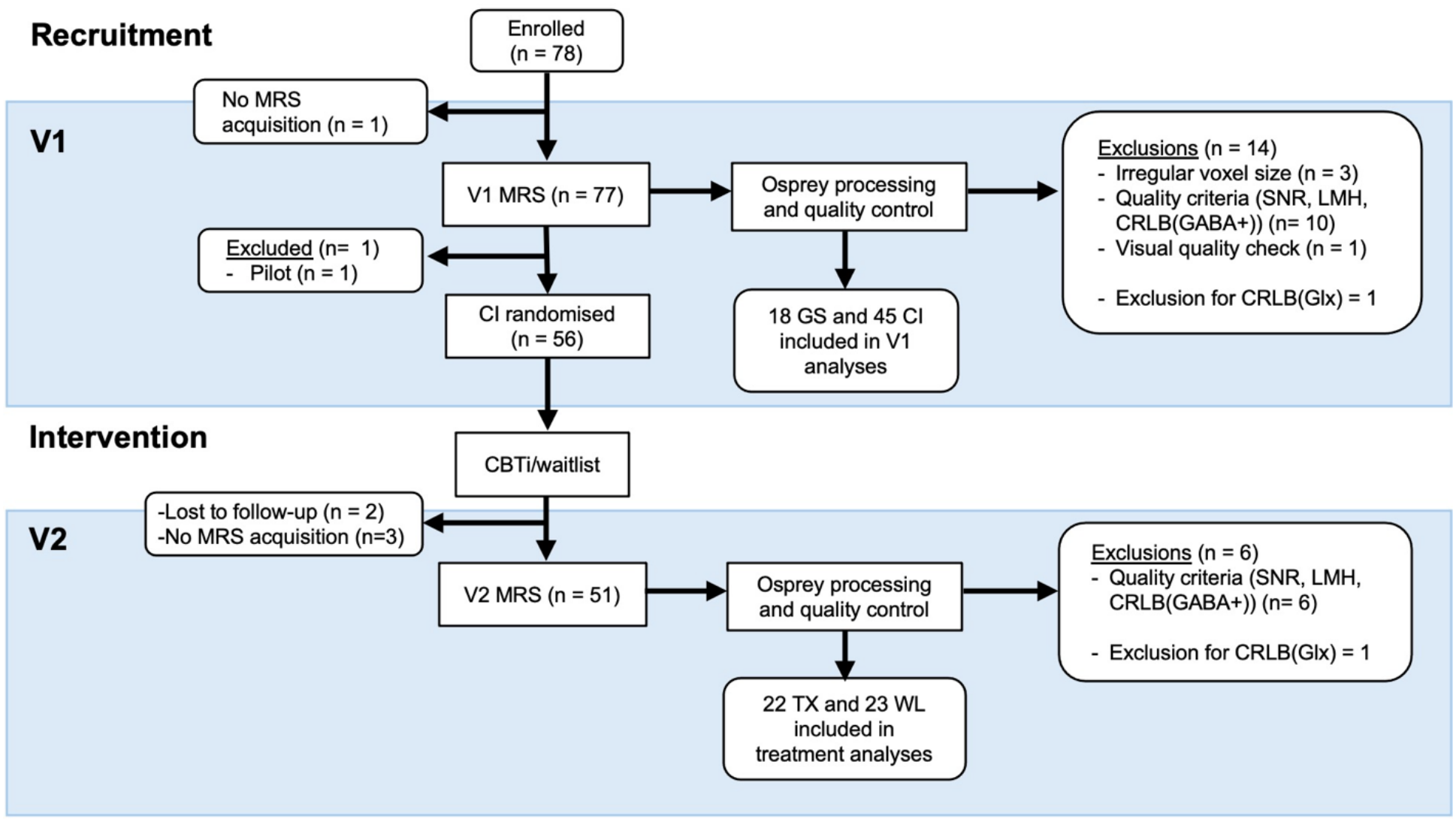
Analyses workflow of MRS data. Are presented the number of participants completing the different steps of the study, the number of acquisitions included at baseline (V1) and post-CBTi/waitlist (V2), and the number of participants excluded at those different steps. GS: good sleeper, CI: chronic insomnia, TX: treatment group, WL: waitlist group, SNR: signal to noise ratio, FWHM: full width at half maximum, CRLB: Cramér-Rao lower bound ratio.

### Insomnia-related differences in GABA+

No significant difference in GABA+ levels between the CI and GS groups at V1 were observed (F=0.375, p=0.593; Table 2). Similarly, GABA+/Glx did not differ between groups (F=0.476, p=0.482). Given baseline difference in age between groups, a sensitivity analysis was performed removing oldest CI participants (n=8), showing similar results (Fig S1).

**Table 2.** Mean metabolite concentrations in GS and CI at V1 and between-group comparison.

|  | **GS** | **CI** | **p-value** | **d’[CI<sub>95%</sub>]** |
|---|---|---|---|---|
| **GABA+ (i.u)** | 9.56 ± 1.46 | 10.1 ± 2.5 | 0.593 | 0.253[-0.297, 0.800] |
| **GABA+/Glx** | 0.323± 0.119 | 0.341± 0.133 | 0.482 | 0.141[-0.408, 0.690] |
| **tNAA (i.u)** | 33.3 ± 2.7 | 32.8 ± 2.3 | 0.330 | -0.206[-0.753, 0.343] |
| **tCho (i.u)** | 6.94 ± 0.80 | 6.93 ± 0.86 | 0.244 | -0.007[-0.551, 0.536] |
| **m-Ins (i.u)** | 18.0 ± 3.9 | 18.8 ± 4.0 | 0.582 | 0.186[-0.395, 0.766] |

Note: Concentration values are presented as mean ± SD. P-values were obtained from robust ANCOVAs. GS: Good sleepers. CI: Chronic insomnia. tCr: total creatine. tNAA: total N-acetylaspartate. tCho: total choline. m-Ins: myo-inositol. i.u: estimated concentrations for tissue composition in institutional units.

### Effect of CBTi on GABA+

Following intervention, there was no effect of Group, Time, or Group × Time interaction (p_s_>0.05) on GABA+ levels. Similarly, no effect of Group or Group × Time interaction (p_s_>0.05) were seen for GABA+/Glx, although a significant decrease of GABA+/Glx with Time was observed (p<0.001) (Fig 4). Detailed results of treatment effect models are shown in supplementary Table S4 and S5.

**Fig 4.**
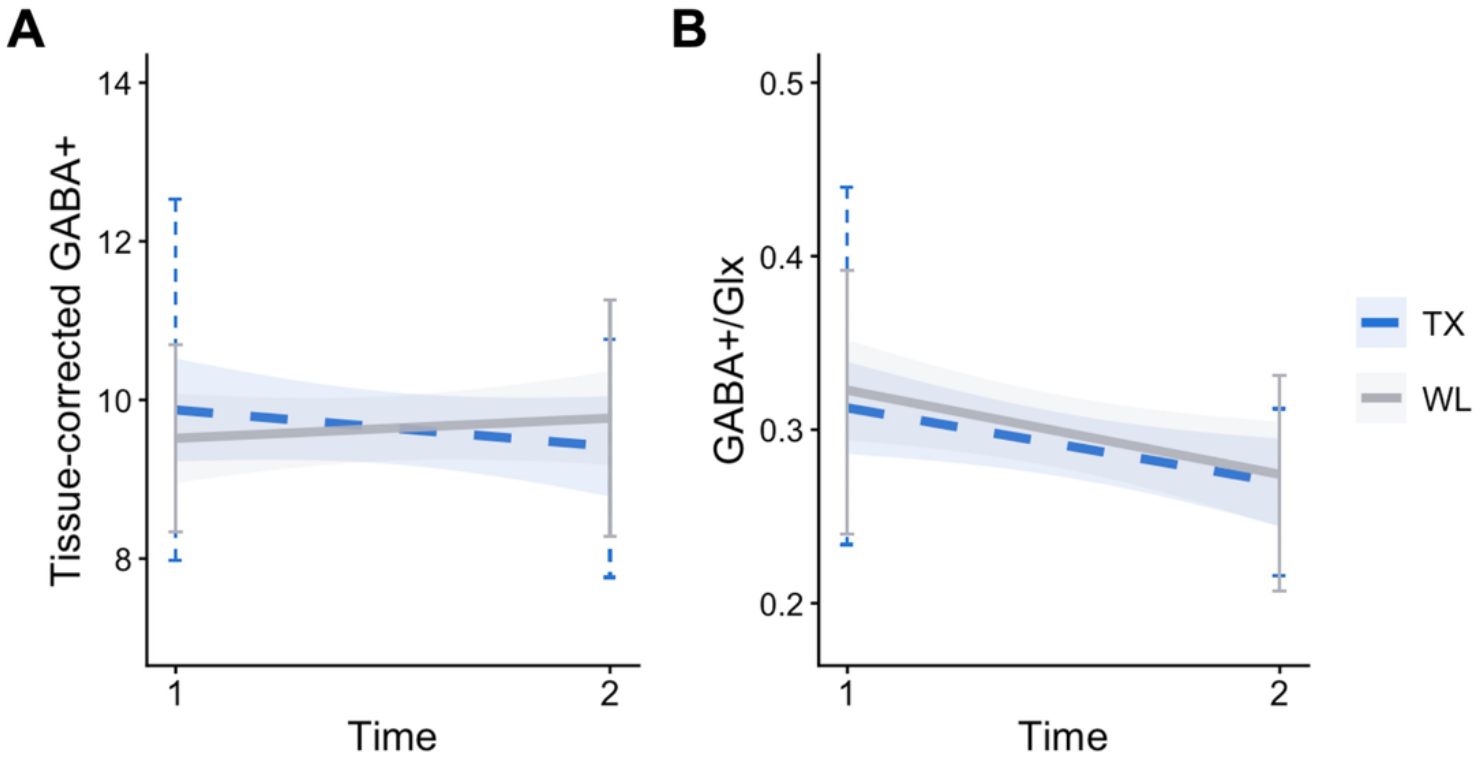
Trajectory of GABA+ (A) and GABA+/Glx (B) before and after CBTi and waitlist. The line represents group means of treatment (TX, in blue, dashed) and waitlist (WL, in gray, continuous) conditions. Shaded areas represent the 95% confidence interval, and vertical bars represent standard deviations.

### Exploratory analyses

#### Relations of metabolite levels with sleep and insomnia measures

***V1*** Linear regressions evaluating the effect of metabolite concentrations, insomnia diagnosis and their interaction on sleep-related questionnaires revealed showed no main effect of GABA+ and of GABA+ × Group interactions on ISI or PSQI (p_s_>0.05). The same was found for GABA+/Glx, with no main effect of GABA+/Glx (ISI: t=-1.97, p=0.054; PSQI: t=-1.64, p=0.107) or of GABA+/Glx × Group interaction (ISI: t=1.85, p=0.070; PSQI: t=2.00, p=0.050).

Moreover, GABA+ levels did not relate to sleep reactivity in FIRST and pre-sleep arousal in PSAS, and no effect of interaction between GABA+ and insomnia group were found (p_s_>0.05).

At V1, participants filled their sleep diary for 12.6 days on average [8:19 days]. No significant main effect of GABA+ or effect of GABA+ × Group interaction on subjective sleep parameters were observed (p_s_>0.05). A significant main effect of GABA+/Glx was seen only prior to FDR correction (t=-2.03, p<0.05, p-FDR=0.179). On the other hand, a significant FDR corrected GABA+/Glx × Group interaction effect was present on subjective SOL (t=2.90, p<0.01, p-FDR<0.05, Fig 5). Specifically, post-hoc analysis showed a positive association with SOL in CI (t=2.27, p<0.05), but a negative association in GS (t=-2.03, p<0.05), indicating the relation between E/I balance and perceived SOL is dependent on group. There was no effect of GABA+/Glx × Group interaction on other sleep-diary derived sleep parameters (p_s_>0.05). No significant main effects were observed for PSG-measured sleep parameters.

**Fig 5.**
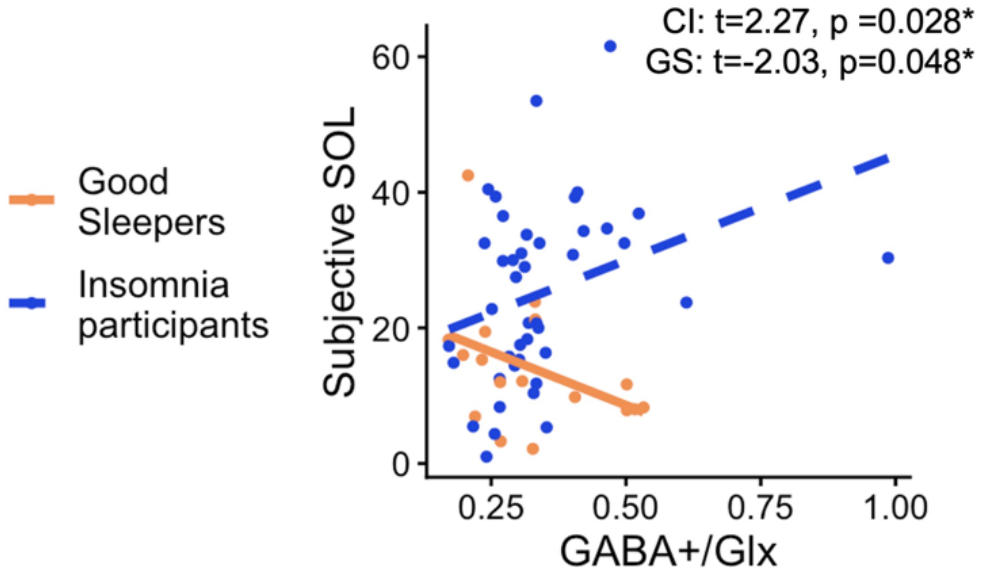
Plot of sleep diary-measured sleep onset latency (SOL, in minutes) and GABA+/Glx ratio in chronic insomnia (in blue, dashed) and good sleeper (in orange, continuous) participants.

To further investigate how sleep parameters may relate to metabolite levels, correlations in CI and GS groups separately are presented in supplementary materials (Table S6). In CI participants, GABA+ levels negatively correlated with subjective number of awakenings, GABA+/Glx positively correlated with subjective SOL, and GABA+/tCr negatively correlated with PSG Arousal Index before but not following FDR correction (p_s_<0.05, p_s_-FDR>0.05).

***With CBTi*** At V2, participants had 12.7 days of sleep diary data on average [7:18 days]. Sleep parameters that showed a significant association with metabolite levels at V1 were investigated through CBTi. For the association between GABA+ and self-reported number of awakenings, the linear mixed model showed significant main effects of ΔGABA+ (t(67.0)=3.58, p<0.001) and 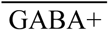 GABA+ (t(50.0)=2.14, p<0.05), as well as Group (TX or WL) × Time interaction (t(33.7)=-2.94, p<0.01), indicating significant effect of CBTi (t=3.40, p<0.01) on subjective awakenings. However, Group × Time interactions were not significant for the relations between GABA+/Glx and SOL (t(39.0)=-1.97, p=0.056) and GABA+/tCr and Arousal Index (t(37.2)=-1.80, p=0.080). No Group × Time × Δ[metabolite] interactions were observed in the models (p_s_>0.05).

#### Impact of objective sleep duration

Objective sleep duration (<6h or ≥6h) did not significantly impact V1 metabolite concentrations nor effects of CBTi on GABA+ and GABA+/Glx (see supplementary materials).

#### Structural and glial metabolites in insomnia vs good sleepers

No significant differences were observed between CI and GS in tissue-corrected tNAA (t=0.692, p=0.495), tCho (t=0.476, p=0.978), and m-Ins (t=-0.642, p=0.526) levels in the ACC (Table 2).

#### Impact of age, insomnia duration and sex

No correlation of age or insomnia duration with GABA+ (age: τ=-0.113, p=0.098, insomnia duration: τ=0.0226, p=0.839) or GABA+/Glx (age: τ=-0.0649, p=0.462, insomnia duration: τ=-0.0540, p=0.631) were observed.

GABA+ did not differ according to sex (W=465, p=0.972). However, GABA+/Glx was found to be higher in females than males (W=306, p<0.05, d’[CI_95%_]=0.494[0.030, 1.010]), suggesting higher excitability in males. To adequately account for the impact of sex, sex-stratified analyses for V1 comparisons were done (Salminen et al. 2022) and showed a higher GABA+/Glx in CI compared to GS when considering only male participants (GS: 0.270 ± 0.103, CI: 0.315 ± 0.070; W=31, p<0.05), while this was not seen for female participants (GS: 0.376 ± 0.115, CI: 0.355 ± 0.156; W=160, p=0.325, Fig S2).

## Discussion

This study aimed to compare levels of GABA in the ACC between individuals with chronic insomnia (CI) and good sleepers (GS), and in CI following CBTi when compared to a waitlist condition. We did not observe evidence of baseline differences or treatment effects, suggesting GABA levels are preserved in the ACC of individuals with chronic insomnia and that CBTi has no effect on ACC GABA concentrations. However, our study found that ACC GABA and E/I balance related to nocturnal symptoms of insomnia.

Contrary to our initial hypothesis of lower GABA in CI, GABA levels did not differ between CI and GS groups in the ACC at baseline. These results are consistent with some previous findings reporting no group differences (Spiegelhalder et al. 2016; Benson et al. 2020), while contradicting others who had observed lower GABA globally and in the ACC (Winkelman et al. 2008; Plante et al. 2012). Hence, this study does not support altered ACC GABA, nor altered E/I balance, as a characteristic or neuronal marker of chronic insomnia.

The heterogeneity of results between studies of MRS in insomnia may be caused by methodological differences, such as differences in processing, data quality or exclusion criteria for comorbidities. Notably, in contrast to previous studies, this study uses water-scaled concentrations corrected for tissue composition of the voxel as primary outcome. As Cr levels can vary with voxel composition and between individuals, and are affected by age and insomnia (Gussew et al. 2012; Miller et al. 2017), the use of tissue-corrected concentrations reinforces the present findings. Indeed, in this study, tissue-corrected GABA yielded slightly different findings of relations with sleep parameters when compared to tCr-referenced GABA. This study also included a screening PSG with thorough exclusion of obstructive sleep apnea, a condition which has been independently linked to GABA deficits that may have confounded previous findings (Macey et al. 2016; Pereira et al. 2017). Studies also differ in the timing of the MRS acquisition, the present study measuring GABA levels with consistent timing in the evening, when impaired de-arousal would be the most impactful (Dressle and Riemann 2023; Yu et al. 2024). Though Spiegelhalder et al. (2016) indicated no diurnal effects on GABA levels in CI, this may nevertheless affect measures of Glx, tNAA and tCho (Soreni et al. 2006; Al-iedani et al. 2018).

To our knowledge, this study was the first to investigate GABA following CBTi. Our results showed no effect of CBTi on GABA or GABA+/Glx in the ACC. Given there was no baseline difference in CI, CBTi could not normalise neurochemistry, but this study suggests CBTi does not additionally modify GABAergic inhibition or E/I balance. GABAergic neurotransmission is highly involved in pharmacological treatment of insomnia (Lie et al. 2015), and repeated transcranial magnetic stimulation over the dorsolateral prefrontal cortex appears to increase GABA in that region and in the serum of participants with insomnia (Feng et al. 2019; Zhang et al. 2022). Although MRS GABA has not been studied in pharmacological treatments of insomnia, CBTi may possess less pronounced and specific neurobiological effects compared to other types of treatment, similar to what is seen in the treatment of depression (Sanacora et al. 2006), or may require more time, as effects of CBTi on physiology and neurotransmission would be second to behavioural and psychological changes. This would also align with reports of inconsistent evidence regarding effects of CBTi on objective measures of sleep (Mitchell et al. 2019; Edinger et al. 2021; Perrault et al. 2022; Gong et al. 2026).

We also aimed to explore how GABA and E/I balance in the ACC relate to markers of sleep. Our results suggest a positive association of GABA+/Glx with subjective SOL in individuals with CI, but a negative association in GS. This could indicate that in healthy sleep, higher proportional inhibition or lower excitability is linked with faster sleep onset, which is consistent with our understanding of the mechanisms underlying sleep onset (Gvilia 2010). On the contrary, when insomnia occurs, lower excitability would be associated with more difficulties initiating sleep. Interestingly, this association was not observed with objective SOL. Although this might be caused by limited reproducibility of a single night of PSG in insomnia (Klau et al. 2026), it may also specifically relate with perception of sleep. Indeed, individuals with insomnia tend to overestimate their SOL (Vanable et al. 2000), and higher metabolism in the ACC during sleep has been associated to higher subjective-objective discrepancy in SOL (Kay et al. 2017). Despite mechanisms of this discrepancy being poorly understood (Joo et al. 2025), our findings may suggest an involvement of altered E/I balance. The opposing direction of this relation in CI compared to GS may thus indicate that how cortical excitability modulates sleep onset or its perception is disturbed in insomnia.

Though other associations were not specifically linked with diagnosis of insomnia, our findings suggest that lower GABA levels in the ACC may be associated with worse sleep in CI. In particular, a negative association of GABA with more frequent nocturnal arousals was observed, both subjectively (number of awakenings) and objectively (Arousal Index), indicating difficulty maintaining sleep in individuals with lower GABA. This appears consistent with GABA neurotransmission being involved in sleep regulation and with previous findings linking lower GABA to longer WASO (Morgan et al. 2012; Benson et al. 2020), though this particular correlation was not replicated here. It has been hypothesized that dysfunctional inhibitory processes in CI could lead to disinhibition of wakefulness and hyperarousal (Bastien et al. 2008; Kay and Buysse 2017; Dressle and Riemann 2023). Hence, we suggest that lower GABA could result in disinhibition of the ACC, promoting a state of arousal which could in turn facilitate awakenings (Critchley et al. 2003; Hein et al. 2017). Altered neurotransmission in the ACC might also contribute to the differences in connectivity and activity of major brain networks seen in insomnia (Khazaie et al. 2017; Levar et al. 2019). However, these findings should be interpreted with caution as the correlations did not remain significant following FDR correction.

Despite these associations, metabolite levels did not relate to self-reported insomnia severity and sleep quality, not exhibiting the negative associations with ISI and PSQI reported by others in occipital regions (Morgan et al. 2012; Meyerhoff et al. 2014).

In addition, CBTi did not seem to affect relations between GABA and sleep parameters, and metabolite levels did not influence effect of CBTi on sleep. Together with the absence of change in GABAergic inhibition or E/I balance following CBTi, this does not support changes in those neurotransmitters as a potential mechanism through which CBTi would reduce insomnia.

Exploratory analyses also suggest that GABA levels are not related to pre-sleep arousal or sleep reactivity. Sleep reactivity having been linked to cognitive-emotional hyperarousal (Kalmbach et al. 2018) and PSAS being a validated measure of arousal in insomnia (Puzino et al. 2020), this suggests that, despite being present, clinically-measured hyperarousal may not be reflected by changes in ACC GABA. This might indicate a dissociation between the different domains of hyperarousal, such that cognitive hyperarousal could present without cortical hyperarousal, at least when considering loss of inhibition in the ACC. Further studies are however needed to clarify how self-reported hyperarousal relates to physiological and neurological measures and identify the neuronal basis of sleep reactivity and perceived arousal (Kalmbach et al. 2018; Dressle and Riemann 2023).

Moreover, no effect of objective sleep duration group on GABA+ levels or treatment effect were found, suggesting that individuals with CI and short sleep duration do not have lower GABA or altered effect of CBTi compared to CI with normal sleep duration. Thus, this phenotype did not allow further distinction of participants in regard to GABAergic inhibition in insomnia. Still, the substantial heterogeneity of the insomnia population highlights the need to reproduce neuroimaging results, and to further characterise the cause of this heterogeneity (Tahmasian et al. 2018; Spiegelhalder et al. 2026).

Finally, through observation of structural and glial metabolites, our study also does not suggest changes in neuronal and cellular membrane integrity or astrocytic activity. Coupled with previous results, (Winkelman et al. 2008; Plante et al. 2012), cortical levels of NAA, Cho and m-Ins appear preserved in insomnia, though Cho might be altered in sub-cortical regions (Fan et al. 2024; Dai et al. 2026).

Certain limitations of this study should be taken into account when considering the present results. Some variables which could influence both GABA and sleep have not been accounted for, and should be considered in future studies. This includes variables linked to mood (Peng et al. 2025) and to women’s health (Proserpio et al. 2020; Gilfarb and Leuner 2022), particularly, changes in GABA concentrations occur during periods of hormonal change such as menstrual cycle, pregnancy and menopause (Gilfarb and Leuner 2022). Moreover, though sample size was higher than all previous studies investigating 1H-MRS in insomnia, and deemed sufficient to detect insomnia-related differences, correlations and sub-group differences as investigated in exploratory analyses may have benefited from a larger sample. In particular, our sample was mostly female, limiting the statistical power for sex-stratified comparisons. Still, our results uncovered a potential sex difference in the effect of chronic insomnia on E/I balance, finding higher GABA+/Glx in males with CI compared to male GS. Those results should be replicated in future research but underline the necessity of taking sex into account when investigating E/I dynamics and highlight the relevance of studying E/I balance in insomnia research.

Additionally, single-voxel MRS was acquired in only one region (the ACC) in this study. This limits generalisability to other regions which, depending on their function, may be differentially impacted by insomnia.

To conclude, this study supports preserved GABA levels in the ACC of individuals with chronic insomnia, but suggests lower inhibition of the ACC may contribute to sleep disturbances. It also contributes to emerging research investigating neurobiological effects of insomnia treatment, indicating ACC GABA is not modified following CBTi. Future research may complement these findings by examining the effects of CBTi on other markers of hyperarousal, excitability and inhibition in insomnia such as event-related potential components or transcranial magnetic stimulation-evoked-potentials (Dyke et al. 2017; Yu et al. 2024), use multimodal frameworks to investigate how neural biomarkers relate to each other (Vargas et al. 2020), and include long-term follow-up.

## Data Availability

The data underlying this article will be shared on reasonable request to the corresponding author.

## Acknowledgments

<u>Students:</u> Antonia Maltezos, Jonah Miller-Smith, Saba Sarani, Tinhinane Kessai, Mila Goulon, Victoria D’Amours, Kazem Habibi-Tanha, Zehra Güngör, Ilona Scellier-Dekens, Alesar Hamati, Kimia Motevalli, Dania Takach, Claire Dyment, Ophélia Fontaine, Quin Lagden

<u>CBTi providers:</u> Caroline Desrosiers, Rosemarie Perrault, Nyissa Walsh, Chantal Paquin, Warren Caldwell, Oren Weiner

<u>MRI technicians:</u> Antonys Melek, Dwayne Thompson

<u>Sleep Technologists:</u> Elinah Mozhentiy, Madeline Dickson

<u>Funding:</u> Other grants: CIHR; Quebec Sleep Research Network; Concordia University, Center for Studies in Behavioral Neurobiology, Quebec Bio-Imaging Network, FRQ-S

## Author contributions

Clara Vo-Dignard (Conceptualization, Formal Analysis, Investigation, Writing – original draft), Niels T. de Joode (Conceptualization, Methodology, Writing – original draft), Aurore A. Perrault (Conceptualization, Methodology, Investigation, Data Curation, Writing – review & editing), Mathilde Reyt (Investigation, Writing – original draft), Florence Borgetto (Conceptualization, Investigation, Methodology, Project Administration, Writing – original draft), Kirsten Gong (Investigation, Data Curation, Writing – review & editing), Emma-Maria Phillips (Investigation, Data Curation, Writing – review & editing), Nyissa A. Walsh (Investigation, Data Curation, Writing – review & editing), James Garneau (Investigation, Data Curation, Writing – review & editing), Lukia Tarelli (Investigation, Project Administration), Jennifer McGrath (Writing – review & editing), Josée Savard (Writing – review & editing), Sophie Schwartz (Writing – review & editing), Jean-Philippe Gouin (Funding Acquisition, Supervision, Writing – review & editing), Thien Thanh Dang-Vu (Conceptualization, Funding Acquisition, Supervision, Writing – review & editing).

