## Supplementary Materials for "1H-MRS GABA in chronic insomnia and following cognitive behavioural therapy"

**Supplementary results**

**Correlation with sleep parameters**

***Sleep diary parameters*** In CI participants, **GABA+ levels were negatively correlated with subjective number of awakenings (**τ=-0.197, p<0.05**, p-FDR=0.121**, Table S6) **before FDR correction**. GABA+ did not significantly correlate with sleep-diary derived TST, SOL, WASO or SE in CI and did not correlate with sleep parameters in GS (p_s_>0.05). Moreover, GABA+/Glx positively correlated with subjective SOL (τ=0.251, p<0.05, **p-FDR=0.089**) in CI, though not after FDR correction. No other association of sleep parameters with E/I balance were found (p_s_>0.05).

***PSG parameters*** No correlation of tissue-corrected GABA+ nor GABA+/Glx with objective PSG-measured sleep parameters were observed in CI and GS (p_s_>0.05, Table S6). However, a significant negative correlation of GABA+/tCr with Arousal Index was found in CI (τ=-0.199, p<0.05, p-FDR=0.158).

**Analyses of creatine-referenced GABA**

***Primary analyses* Similarly to tissue corrected GABA+, no significant difference in GABA+/tCr was found between CI and GS (GS:** 0.385 ± 0.071, CI: 0.414 ± 0.100; **F=1.10, p=0.286, d’**[CI_95%_]=0.310[-0.241, 0.858]**). No significant effect of treatment on GABA+/tCr was likewise found (Table S4).**

***Relations to sleep variables* No significant main effect GABA+/tCr or GABA+/tCr × Group interaction on ISI or PSQI scores, or on sleep parameters were observed (p_s_>0.05). Additionally, GABA+/tCr did not correlate significantly with subjective sleep parameters at V1 in CI or GS (p_s_>0.05).**

***Impact of age, insomnia duration and sex* An association of age with GABA+/tCr was seen, such that higher age correlated with decreased GABA+/tCr (τ=-0,168, p=0.027). No effect of sex (W=442, p=0.720) or insomnia duration (τ=-0.163, p=0.142) on GABA+/tCr was observed.**

**Impact of objective sleep duration**

**Thirty-one participants (52%) with CI presented with TST < 6h at V1 PSG, and 29 (48%) with TST ≥ 6h. Neither GABA+ levels (χ2=0.657, df=2, p=0.720) nor GABA+/Glx (χ2=0.629, df=2, p=0.730) were different between the two CI sub-groups or with GS. Looking at treatment effect, objective short sleep duration did not influence effect of CBTi on GABA+ (t(56.6)=-0.215, p=0.831) or GABA+/Glx (t(73.0)=0.079, p=0.937).**

**Supplementary tables and figures**

**Table S1. MRS methodology following minimum reporting standards (Lin et al. 2021)**

| 1. Hardware | |
| --- | --- |
| Field strength (T) | 3T |
| Manufacturer | **GE Healthcare, Waukesha, USA** |
| Model (software version) | Discovery MR750 3T (24.0) |
| RF coils | Nova Medical 3T 32 Channel Head Coil |
| Additional hardware | N/A |
| 2. Acquisition | |
| Pulse sequence | MEGA-PRESS |
| Volume of interest (VOI) location | Dorsal anterior cingulate cortex |
| Nominal VOI size (mm^3^) | 30 × 20 × 25 mm^3^ |
| Repetition time (TR), echo time (TE) (ms) | TR/TE = 2000/68 ms |
| Total number of averages per spectrum | 44 averages |
| Additional sequence parameters   i. Spectral width (Hz) ii. Number of spectral points iii. Editing pulse frequencies (ppm) | 5000 Hz  4096 data points  ON: 1.90 ppm, OFF: 7.50 ppm |
| Water suppression method | VAPOR |
| Shimming method | Automated B_0_ shimming |
| 3. Data analysis methods and outputs | |
| Analysis software | Osprey version 2.10 |
| Processing steps deviating from quoted reference or product | Probabilistic spectral alignment. Fitting range [0.5 : 4] ppm and baseline knot spacing of 0.55 ppm. |
| Output measure | Water-scaled tissue corrected concentrations (i.u) |
| Quantification references and assumptions, fitting model assumptions | Default basis set |
| 4. Data quality |  |
| Reported variables | SNR, **FWHM**(creatine and water) (Table S3) |
| Data exclusion criteria | SNR < 12 or **FWHM(water) > 13 Hz** |
| Quality measures of postprocessing model fitting | CRLB(GABA+) > 20% |
| Sample spectrum | Figure 2 B and C |

**Table S2. Sample characteristics of intervention groups at V1 and V2**

|  | **TX** | | **WL** | | **p** |
| --- | --- | --- | --- | --- | --- |
|  | V1 | V2 | V1 | V2 |  |
| N | 29 | 26 | 27 | 25 |  |
| **Age (years**) | 44.2 ± 10.9 |  | 42.4 ± 11.5 |  | 0.572 |
| **Female sex (%)** | 18 (62%) |  | 17 (63%) |  | 1.00 |
| **Insomnia duration (years)** | 14.6 ± 13.6 |  | 8.92 ± 9.46 |  | 0.0750 |
| **ISI** | 16.6 ± 4.0 | 7.04 ± 2.65 | 12.3 ± 7.4 | 10.1 ± 7.1 | **<0.001***** |
| **PSQI** | 2.95 ± 2.65 | 3.10 ± 1.45 | 2.95 ± 2.65 | 9.70 ± 2.73 | 0.0147* |

Note: Values are presented as mean ± SD or n(%). P-values were obtained using Student’s t-test Pearson’s χ² test, Wilcoxon rank-sum test for demographic characteristics, and from **Group × Time interaction of linear mixed model of treatment effect (ISI, PSQI)**. TX: Treatment group. WL: Waitlist group. PSQI: Pittsburgh Sleep Quality Index. *: p<0.05; ***: p<0.001.

**Table S3.** Measures of spectral and fitting quality and voxel composition of MRS

|  | **GS** | **CI** | | **p** | |
| --- | --- | --- | --- | --- | --- |
|  | **V1** | **V1** | **V2** | **GS vs CI** | **V1 vs V2** |
| SNR | 80.3 ± 18.9 | 71.0 ± 19.8 | 74.4 ± 18.2 | 0.105 | 0.783 |
| FWHM(tCr) | 7.97 ± 3.43 | 8.83 ± 4.44 | 8.58 ± 4.25 | 0.701 | 0.428 |
| FWHM(water) | 8.03 ± 2.66 | 8.46 ± 3.02 | 8.25 ± 2.77 | 0.821 | 0.853 |
| CRLB(GABA+) | 11.5 ± 4.9 | 12.9 ± 5.6 | 11.5 ± 3.3 | 0.162 | 0.678 |
| CRLB(Glx) | 6.81 ± 6.65 | 9.81 ± 9.05 | 7.22 ± 4.98 | 0.392 | 0.630 |
| CRLB(tNAA) | 8.97 ± 9.85 | 13.2 ± 15.2 | 8.85 ± 7.04 | 0.337 | 0.779 |
| CRLB(tCho) | 6.32 ± 6.93 | 9.63 ± 11.54 | 8.92 ± 7.61 | 0.202 | 0.255 |
| CRLB(m-Ins) | 15.5 ± 16.0 | 37.6 ± 108.2 | 17.2 ± 20.8 | 0.163 | 0.527 |
| Frequency shift | -3.42 ± 0.90 | -3.69 ± 1.13 | -3.56 ± 1.47 | 0.452 | 0.665 |
| Residuals (OFF) | 3.11 ± 1.86 | 4.58 ± 14.01 | 3.33 ± 6.03 | 0.200 | 0.923 |
| Residual (difference) | 2.67 ± 1.28 | 3.19 ± 4.82 | 2.26 ± 1.16 | 0.221 | 0.201 |
| Gray matter | 57.5 ± 5.1 | 55.5 ± 4.0 | 55.5 ± 4.3 | 0.120 | 0.661 |
| White matter | 19.7 ± 3.7 | 22.7 ± 4.3 | 22.7 ± 4.5 | 0.0059** | 0.463 |
| CSF | 22.8 ± 3.9 | 21.8 ± 3.8 | 21.8 ± 4.6 | 0.362 | 0.758 |

Note: Values are presented as mean ± SD. **p-values from t test or** Wilcoxon rank-sum tests are presented. FWHM and frequency shift are shown in Hz. CRLB, residuals and tissue fractions are shown in %. SNR: signal to noise ratio. FWHM: full width at half maximum. CRLB: Cramér-Rao lower bound ratio. CSF: cerebrospinal fluid.

**Table S4. Mean metabolite concentrations in TX and WL groups at V1 and V2 and results of treatment effect analyses**

|  | **V1** | | **V2** | |  |  |  |  |  |  |
| --- | --- | --- | --- | --- | --- | --- | --- | --- | --- | --- |
|  | **TX** | **WL** | **TX** | **WL** | **parameter** | **estimate** | **S.E.** | **t** | **df** | **p** |
| **Tissue-corrected GABA+ (i.u.)** | **10.3 ± 2.28** | **9.52 ± 1.18** | **9.26 ± 1.50** | **9.77 ± 1.49** | **Group** | -0.0716 | 0.190 | -0.389 | 46.7 | 0.699 |
|  |  |  |  |  | **Time** | 0.190 | 0.172 | 1.11 | 46.1 | 0.275 |
|  |  |  |  |  | **Age** | -0.0188 | 0.0178 | -1.06 | 49.4 | 0.296 |
|  |  |  |  |  | **Sex** | -0.150 | 0.206 | -0.732 | 49.4 | 0.468 |
|  |  |  |  |  | **Group × Time** | -0.289 | 0.172 | -1.68 | 46.1 | 0.100 |
| **GABA+/tCr** | 0.419 ± 0.102 | 0.391 ± 0.049 | 0.378 ± 0.061 | 0.390 ± 0.066 | **Group** | -0.00557 | 0.00792 | -0.704 | 47.4 | 0.485 |
|  |  |  |  |  | **Time** | 0.0109 | 0.00707 | 1.55 | 45.5 | 0.129 |
|  |  |  |  |  | **Age** | -0.00191 | 0.000765 | -2.49 | 50.0 | 0.0160* |
|  |  |  |  |  | **Sex** | -0.0105 | 0.00883 | -1.19 | 49.9 | 0.238 |
|  |  |  |  |  | **Group × Time** | -0.00809 | 0.00709 | -1.14 | 45.4 | 0.260 |
| **GABA+/Glx** | **0.337 ± 0.103** | **0.316 ± 0.076** | **0.264 ± 0.048** | **0.269 ± 0.062** | **Group** | 0.0251 | 0.0258 | 0.971 | 49.5 | 0.336 |
|  |  |  |  |  | **Time** | -0.0601 | 0.0163 | -3.68 | 41.1 | **<0.001***** |
|  |  |  |  |  | **Age** | 7.10×10⁻⁶ | 0.000789 | 0.009 | 43.0 | 0.993 |
|  |  |  |  |  | **Sex** | 0.0198 | 0.0183 | 1.09 | 43.0 | 0.284 |
|  |  |  |  |  | **Group × Time** | -0.0139 | 0.0164 | -0.851 | 41.1 | 0.400 |

Note: Concentration values are presented as mean ± SD. Are presented statistical values obtained with linear mixed-effects models assessing CBTi effect. TX: Treatment group. WL: Waitlist group. tCr: total creatine. S.E.: standard error. df: degrees of freedom. i.u.: institutional unit, estimated concentrations corrected for tissue composition.

**Table S5.** Effect sizes of treatment effect analyses.

|  | **Tissue-corrected GABA+** | **GABA+/tCr** | **GABA+/Glx** |
| --- | --- | --- | --- |
| **d’_between_ V1** | 0.457[-1.095, 0.182] | -0.424[-1.083, 0.235] | 0.295[-0.318, 0.909] |
| **d’_between_ V2** | 0.275[-0.369, 0.920] | 0.078[-0.587, 0.743] | -0.075[-0.697, 0.547] |
| **d’_within_ TX** | 0.606[-0.023, 1.235] | 0.590[-0.045, 1.225] | 0.984[0.351, 1.617] |
| **d’_within_ WL** | -0.126[-0.738, 0.487] | 0.088[0.530, 0.705] | 0.614[-0.014, 1.241] |

Note: Effect sizes are presented as d’[CI_95%_] obtained from estimated marginal means between groups per timepoint and within group between timepoints. TX: Treatment group. WL: Waitlist group. d’: Cohen’s d. CI_95%_: 95% confidence interval.

**Table S6.** Correlations of metabolites with sleep parameters in CI and GS

|  | **Sleep parameter** | **Correlation** | | | |
| --- | --- | --- | --- | --- | --- |
|  |  | **GS** | | **CI** | |
|  |  | **τ/r** | **p** | **τ/r** | **p** |
| **Tissue-corrected GABA+ (i.u.)** | Subjective |  |  |  |  |
|  | TST | -0.147 | 0.587 | 0.0566 | 0.294 |
|  | SOL | 0.0604 | 0.744  0.213 | 0.0953 | 0.181 |
|  | Number of awakenings | -0.147 |  | -0.197 | 0.030* |
|  | WASO | -0.166 | 0.186 | -0.169 | 0.053 |
|  | SE | -0.0587 | 0.751 | 0.154 | 0.073 |
|  | Objective |  |  |  |  |
|  | TST | -0.286 | 0.265 | 0.0576 | 0.295 |
|  | SOL | 0.0719 | 0.687 | 0.0812 | 0.448 |
|  | WASO | -0.256 | 0.075 | -0.0158 | 0.441 |
|  | Arousal Index | -0.360 | 0.155 | -0.143 | 0.091 |
|  | SE | 0.215 | 0.204 | -0.0577 | 0.302 |
| **GABA+/tCr** | Subjective |  |  |  |  |
|  | TST | -0.169 | 0.530 | 0.0589 | 0.286 |
|  | SOL | -0.0166 | 0.929 | 0.137 | 0.095 |
|  | Number of awakenings | 0.0300 | 0.871 | -0.153 | 0.072 |
|  | WASO | -0.0300 | 0.436 | -0.130 | 0.106 |
|  | SE | -0.164 | 0.375 | 0.103 | 0.165 |
|  | Objective |  |  |  |  |
|  | TST | -0.410 | 0.103 | 0.0843 | 0.216 |
|  |  | -0.0596 | 0.369 | 0.109 | 0.306 |
|  |  | -0.110 | 0.269 | -0.0170 | 0.437 |
|  | Arousal Index | -0.324 | 0.204 | -0.199 | 0.032* |
|  | SE | 0.244 | 0.172 | 0.0392 | 0.357 |
| **GABA+/Glx** | Subjective |  |  |  |  |
|  | TST | 0.385 | 0.141 | -0.0412 | 0.070 |
|  | SOL | -0.327 | 0.077 | 0.251 | 0.018* |
|  | Number of awakenings | 0.0320 | 0.863 | 0.0787 | 0.457 |
|  | WASO | -0.0770 | 0.678 | 0.117 | 0.271 |
|  | SE | 0.301 | 0.104 | -0.185 | 0.084 |
|  | Objective |  |  |  |  |
|  | TST | -0.0674 | 0.797 | 0.0229 | 0.833 |
|  | SOL | 0.0281 | 0.875 | 0.138 | 0.205 |
|  | WASO | -0.275 | 0.286 | 0.0806 | 0.458 |
|  | Arousal Index | -0.353 | 0.165 | -0.0154 | 0.887 |
|  | SE | 0.421 | 0.092 | -0.00212 | 0.984 |

**Note: Results for Kendall partial rank correlations or Pearson partial correlations accounting for age before FDR correction are presented.** GS: good sleepers. CI: chronic insomnia participants. i.u.: institutional unit, estimated concentrations corrected for tissue composition. tCr: total creatine. TST: total sleep time. SOL: sleep onset latency. WASO: **time awake after sleep onset**. SE: sleep efficiency. ***: p<0.05.**

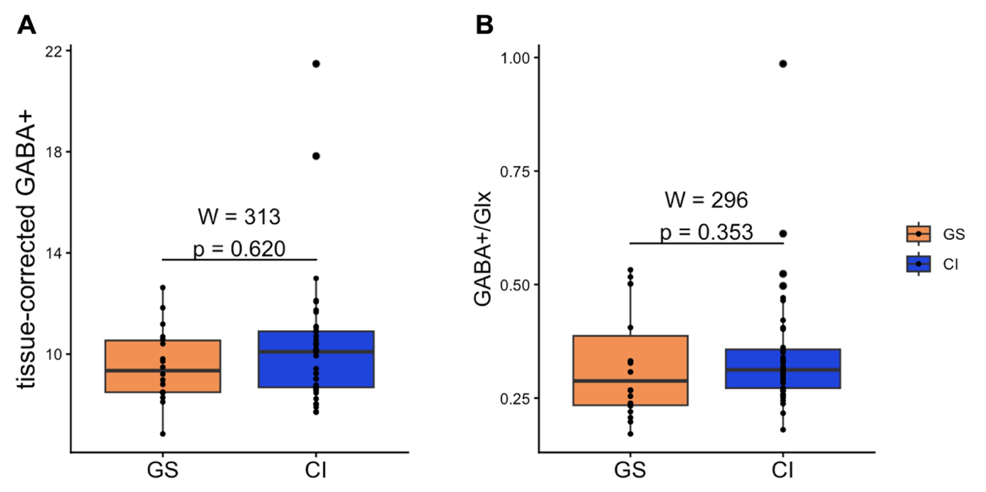

**Fig S1. Sensitivity analysis of comparison of GABA+ (A) and GABA+/Glx (B) in participants with insomnia (CI, in blue) and good sleepers (GS, in orange). 8 participants with CI were removed as to render the age difference non-significant. Following quality control, this resulted in 40 CI and 18 GS. Results from** Wilcoxon rank-sum tests are presented.

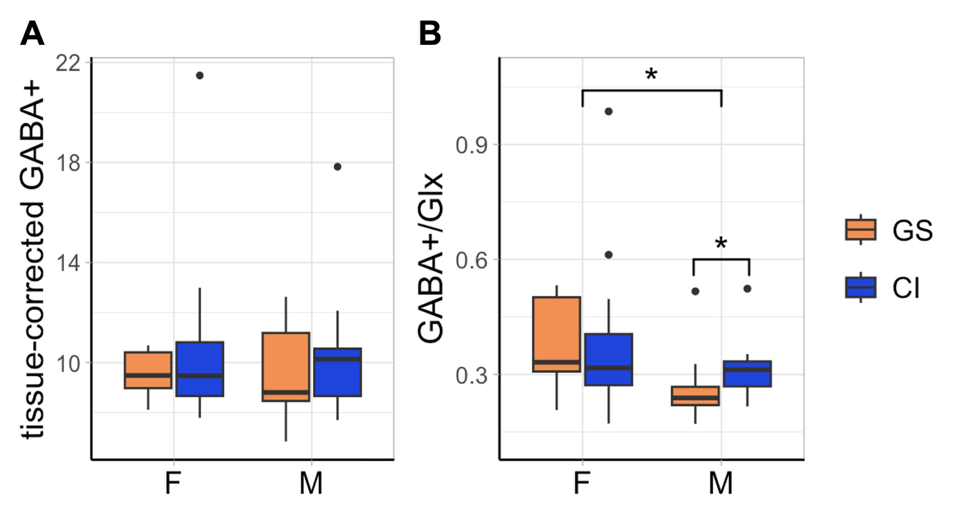

**Fig S2.** Comparison of GABA+ (A) **and GABA+/Glx (B) in female (F) and male (M) participants with insomnia (CI, in blue) and good sleepers (GS, in orange). Are shown significant differences from** Wilcoxon rank-sum tests. ***: p<0.05.**
